# Analysis of Immunologic Biomarkers of Urticaria in Two HIV mRNA Vaccine Trials

**DOI:** 10.64898/2026.12.03.26369586

**Authors:** Allan C. deCamp, Zoe Moodie, Kristen W. Cohen, Tzu-Jung Huang, Helen Lu, Brett Leav, Mary Allen, Jonny Peter, Amanda S Woodward Davis, Johan Vekemans, Steve DeRosa, Nicole Yates, Christopher A. Cottrell, Sarbjit Saini, Steven Robert Head, Ryan McBride, James C. Paulson, Devin Hunt, Ansuya Naidoo, Praveen Alamuri, M. Juliana McElrath, Georgia Tomaras, James G. Kublin, William R Schief, William Hahn, Vincent Muturi-Kioi, Skin AE Working Group

## Abstract

**Background:** Urticaria was reported at higher-than-expected rates in two multicenter phase 1 trials of human immunodeficiency virus (HIV) messenger RNA (mRNA)-lipid nanoparticle vaccines (HVTN 302 and IAVI G002). This was unexpected because this was not observed in clinical testing with closely-related products. This study aims to investigate immunologic biomarkers associated with urticaria.

**Methods:** A harmonized case-control approach was applied. Cases had vaccine-related urticaria and/or angioedema. Non-cases were defined as vaccinated but did not have vaccine-related urticaria, angioedema and/or pruritus. Biomarkers included serum-mediated basophil activation; MRGPRX2 mast cell activation; total IgE; vaccine-specific IgE and IgG; glycan-specific IgG, IgE, and IgM; polyethylene glycol (PEG)-specific Ig, IgG, IgM and IgE; and vaccine-specific CD8 and Th1 and Th2 CD4 T cell responses.

Prespecified nonparametric comparisons incorporated assay-level false discovery rate correction.

**Results:** Total IgE was not elevated in cases versus non-cases in either trial. Vaccine-, glycan-, and PEG-specific IgE responses were absent or minimal. MRGPRX2-associated mast cell activation was similar between cases and non-cases. Basophil activation was transiently increased in some cases but did not reflect symptoms. Antibodies to PEG were common pre-vaccination and increased after vaccination. PEG-specific IgM titers were significantly higher among cases versus non-cases at multiple time points in both trials.

**Conclusions:** Urticaria was not associated with evidence of IgE-mediated responses. PEG-specific IgM was associated with case status in both trials, although the mechanistic significance of this association remains uncertain.

**Graphical abstract:** 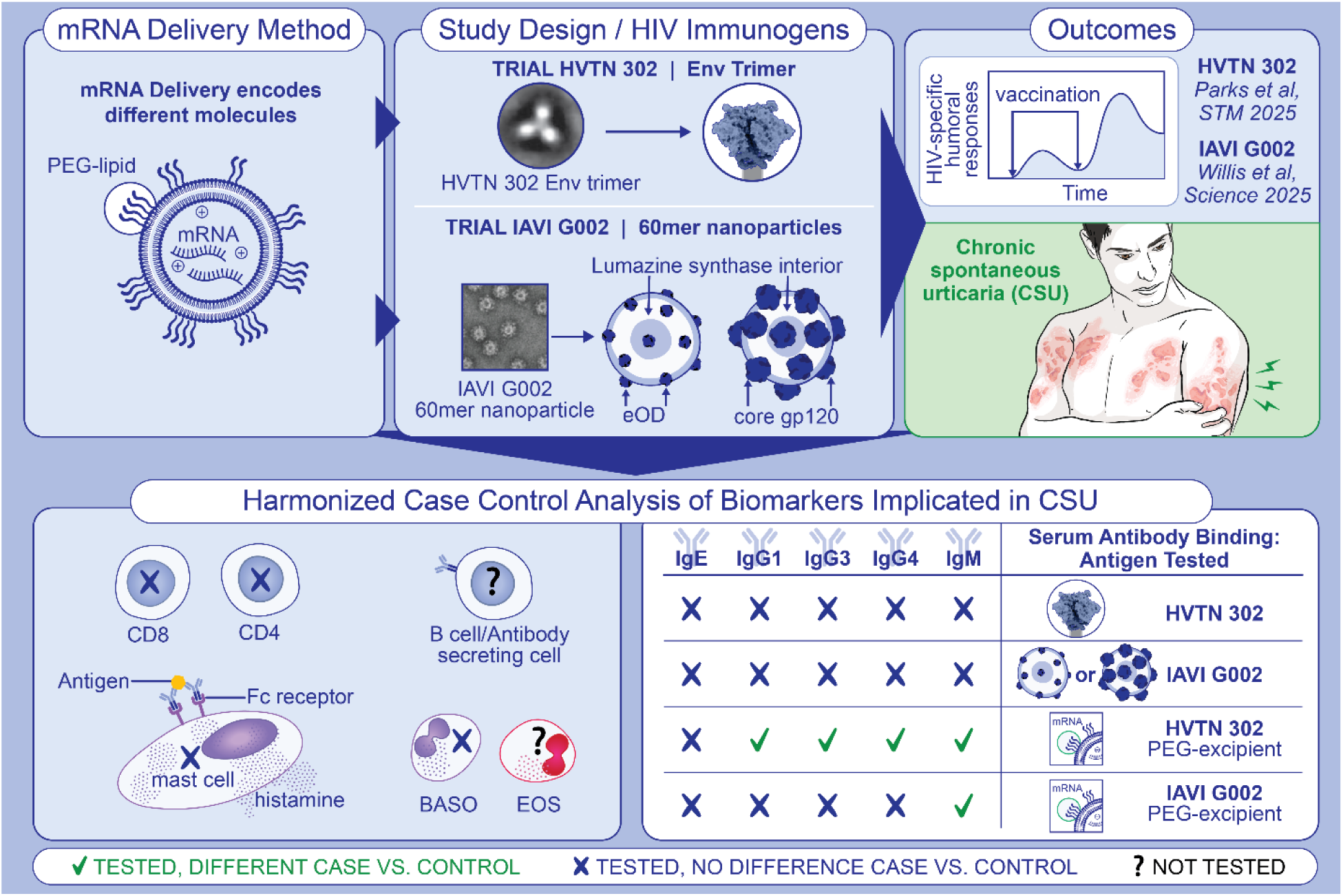

**Highlights:**

- In two trials of mRNA vaccines for HIV, higher-than-expected rates of chronic spontaneous urticaria were observed
- Biomarkers associated with urticarial syndromes were extensively investigated and no clear causal factor was identified
- IgM to polyethylene glycol (an excipient present in both vaccines) was higher in cases than in non-cases at multiple timepoints in both trials, including at baseline in one trial

## Introduction

Elevated rates of chronic spontaneous urticaria (CSU) were observed in two open-label clinical trials of experimental mRNA-LNP-based HIV vaccines. The HVTN 302 and IAVI G002 trials (published previously(1–3)) both utilized the same mRNA-LNP platform to deliver different envelope (Env) glycoprotein antigens.

HVTN 302 tested three variations of an Env sequence that closely mimicked the trimeric structure of the native HIV Env. Chronic urticaria occurred in 5 (4.6%) participants and was observed across vaccine constructs. Events occurred after either the first or second vaccination, were delayed in onset and were generally mild to moderate in severity. Previously analyses identified no association with demographic factors or history of allergy and/or allergy medications, although prior Moderna COVID-19 vaccination was more common among participants who developed urticaria(1).

The vaccine in IAVI G002 contained multimerized Env derivatives with a lumazine synthase backbone. eOD-GT8 60mer was designed to engage specific naïve B cells (“germline targeting”), while core-g28v2 60mer was intended to stimulate their expansion and maturation. Skin adverse events, including urticaria, occurred after both eOD-GT8 and core-g28V2 60mer(2). Chronic urticaria occurred in 6 participants (10%). No clear association was observed between urticaria and demographic factors, allergy history, antihistamine, corticosteroid use, prior Moderna COVID-19 vaccination or COVID-19 illness(2).

Pooled analyses of a large number of non-HIV clinical studies using the same mRNA-LNP platform showed the rate of all urticaria or angioedema to be not significantly different from the placebo/comparator groups (0.27%) and >33-fold lower than the rate in IAVI G002(2). When restricted to chronic urticaria, the rate was >140-fold lower than the rate in IAVI G002 and not different from placebo/non-mRNA vaccine recipients(2). In a large phase 3 trial (NextCOVE), no association was found between the rate of urticaria or angioedema and the number of prior mRNA-LNP vaccinations from the same manufacturer (2,4).

CSU pathogenesis remains incompletely understood; reports of CSU secondary to vaccination have rarely been described (5). CSU is conventionally divided into three primary endotypes: Type I (“autoallergy”), mediated by IgE directed at a variety of autoantigens; Type IIb (“autoimmune”), driven by IgG autoantibodies targeting the high affinity IgE receptor (FcEpsilonRI) or IgE itself; or a combination. However, many patients do not fit cleanly into a single mechanistic category, suggesting that CSU likely represents a heterogeneous spectrum of overlapping immune phenotypes (6).

Herein, we present the results of an exploratory post hoc investigation into the potential mechanisms for urticaria observed across two trials of HIV immunogens. We used clinical and research assays to evaluate biomarkers currently implicated in mechanisms of CSU pathogenesis.

## Methods

### Study Design

A case-control design was used with data from the HVTN 302 trial(3) (Advarra, Columbia, MD registered with OHRP and FDA under IRB #00000971) and the IAVI G002 trial(2) (Emory University IRB #STUDY00002864, UT Health San Antonio IRB #20210339HU, George Washington University IRB #NCR213652, Fred Hutch IRB #FHIRB0010723). Eligible participants were adults without HIV with a low likelihood of acquiring HIV and acceptable screening laboratory parameters. Informed consent was obtained from all trial participants. Both trials excluded pregnant or breastfeeding women and people with prior receipt of any investigational HIV vaccine; receipt of any live, attenuated vaccine or SARS-CoV-2 vaccine within 4 weeks of enrollment; history of serious reaction to any vaccine or any study vaccine component. The HVTN 302 trial also excluded individuals with a history of hereditary, acquired or idiopathic angioedema or idiopathic urticaria within a year of screening. Cases were defined as participants with urticaria (including chronic and transient urticaria and dermatographism) and/or angioedema of any duration deemed related to study product with onset within 42 days of study vaccination. A broader case definition was included as a sensitivity analysis for IAVI G002 where cases were defined by urticaria and/or angioedema and/or pruritus, excluding cholestatic pruritus, gingival pruritus, and neuropathic pruritus, senile pruritus, tumor pruritus and uremic pruritus (MedDRA preferred term). Non-cases were participants who did not meet either case definition and were from the same vaccine group as the cases: IAVI G002 groups: 1, 2, 3, or HVTN 302 groups: 1, 2, 3, 5, but not individually matched.

Time points included study weeks 0, 2, 4, 8, 10 and the first available time point post-urticaria onset (**Figure 1A**).

**Figure 1.**
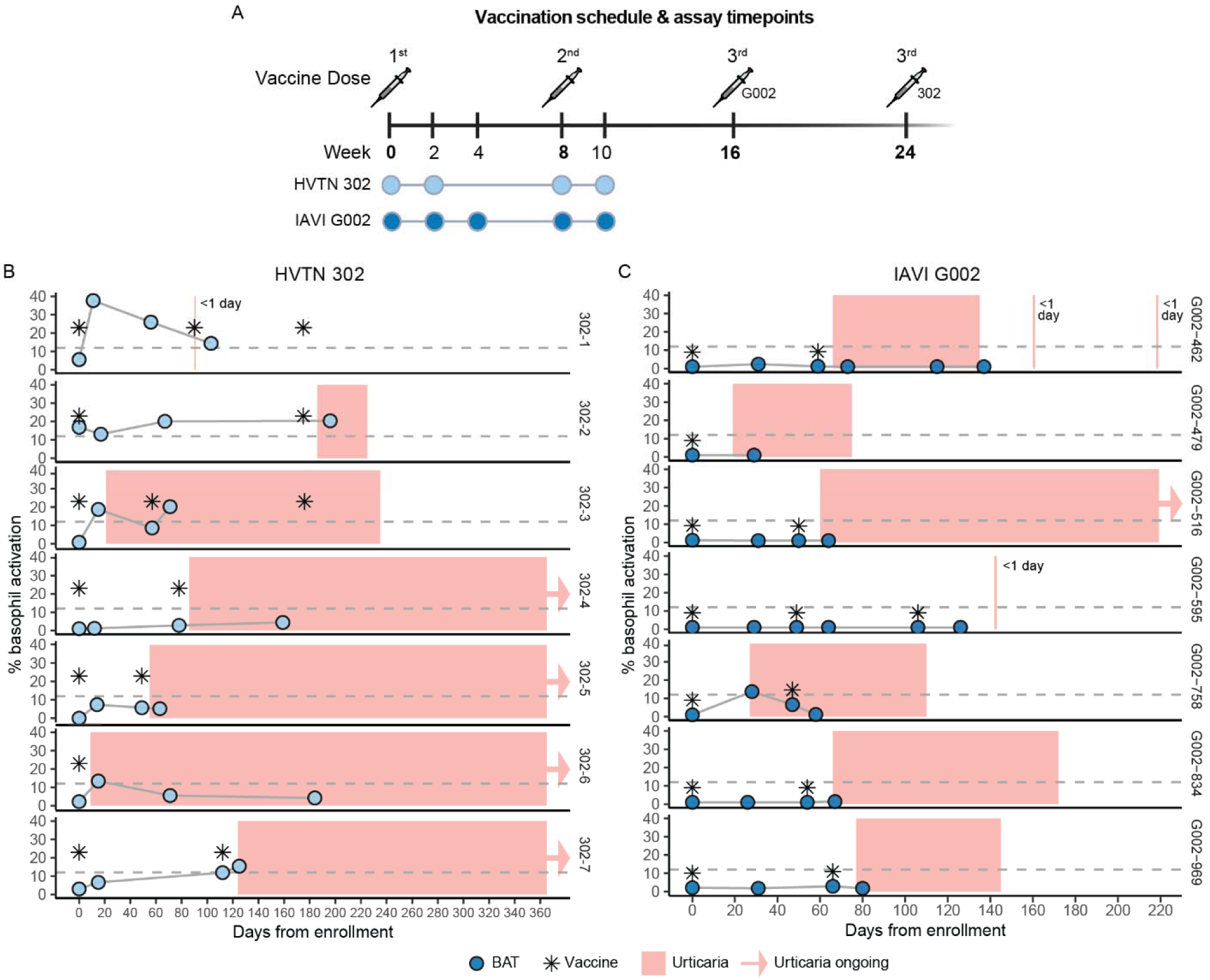
Basophil activation levels and time course of urticaria among cases. A) Schematic of vaccination schedule for HVTN 302 and IAVI G002 (3^rd^ dose not given to all groups in G002). B) Basophil activation levels among HVTN 302 urticarial cases. Case 302-4 and 302-5 received systemic and topical corticosteroids. Cases 302-2, 302-3, and 302-6 received topical corticosteroids. All cases received oral antihistamines. C) Basophil activation levels among IAVI G002 urticarial cases. All cases treated events with oral antihistamines; one case (G002-758) received a short tapering dose of systemic corticosteroids following the occurrence of urticaria. Dashed line indicates upper limit of normal range (12%).

Exploratory immunologic assays were performed to investigate potential mechanisms underlying urticaria adverse events in HVTN 302 and IAVI G002. All assays and statistical analyses were conducted as described in the Supplementary Materials. The exact number of available participants per study varied due to the exclusion of assay data that was unreliable or that failed to meet pre-specified criteria (**Tables S1** and **S2**).

## Results

### Basophil Activation Testing (BAT)

In HVTN 302 and IAVI G002, BAT was only performed on case sera. In HVTN 302, 5 of 7 cases transiently exceeded the normal adult reference range, >12% basophil activation (**Figure 1B**). BAT responses at the first visit after urticaria onset were significantly higher than baseline (median 13.4%, range 4.4–20.4% vs. 2.2%, range 0.0–16.9%; *p* = 0.038). However, the BAT responses did not reflect urticarial severity or chronicity. For example, participant 302-1 with the highest sustained BAT activity had urticaria that resolved within 24 hours. In IAVI G002, only one of the 7 cases had BAT response >12%, at a single timepoint, 4 weeks post-first vaccination (**Figure 1C**).

### MRGPRX2 Mast Cell Activation

In HVTN 302 and IAVI G002, MRGPRX2 responses were similar between cases and matched non-cases at all timepoints and at the first visit following urticaria onset (**Figure S1**). Within cases, responses at the first post-urticaria visit did not differ from baseline.

### Total IgE

In HVTN 302, no significant differences were observed between cases and non-cases at any timepoint (**Figure 2A, Figure S2A**). Among cases, total IgE levels at the first post-urticaria visit were significantly higher compared with baseline (median 86.0 U/mL [range 1.6–510.0] vs. 16.0 U/mL [range 0.7–253.0], *p* = 0.016) but similar to the total IgE levels among non-cases at the same post-baseline timepoint (p=0.29; **Figure S2A**). IAVI G002 urticaria cases demonstrated lower baseline total IgE levels compared with non-cases (median 4.1 vs. 55.0 U/mL, *p* = 0.038; **Figure 2B**). However, no other significant differences were observed (**Figure 2B, Figure S2B**; all *p* > 0.17). There were no fold-change differences in total IgE responses among cases vs. non-cases across timepoints in either trial (**Figure S2C**).

**Figure 2.**
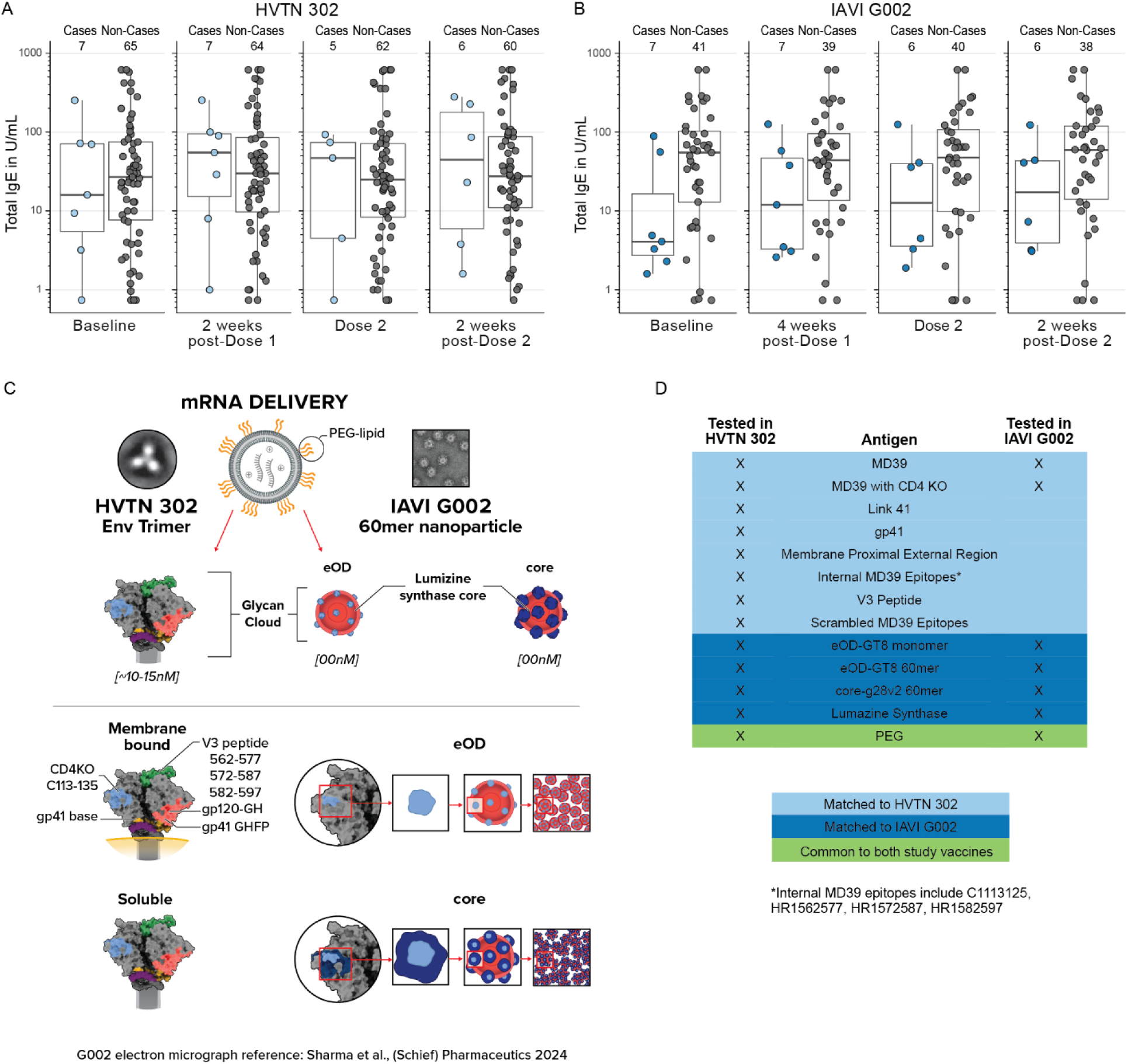
Total IgE and antigen-specific antibody assessments among cases and non-cases. Total IgE (U/mL) over time among cases and non-cases in A) HVTN 302 and in B) IAVI G002. Boxplots display the distribution of response with medians indicated by midlines and upper and lower limits of box indicating 75^th^ and 25^th^ percentile. In HVTN 302, no significant differences were seen between cases and non-cases at any timepoint (all p > 0.69). In IAVI G002, cases had significantly higher total IgE than non-cases at week 0 (p = 0.038) with no significant differences at other timepoints (all p > 0.18). C) Diagram comparing immunogens tested HVTN 302 and IAVI G002/G003 and location of various epitopes. D) Table of antigens used in binding antibody multiplex assay (BAMA) both trials demonstrating with colors demonstrating which antigens were included in which vaccines.

### IgE Antibody Responses to vaccine antigens, glycans and PEG

IgE against the vaccine-matched proteins, glycans and PEG were assessed for each study **(Figure 2C, 2D, and S3)**. No statistically significant differences in glycan- or PEG-specific IgE responses were observed between cases and non-cases at any time point in either trial. In HVTN 302, antigen-specific IgE responses were consistently low across all antigens and timepoints, with median net MFI values <10 (**Figure S3A, S3B**, **Table S3).** Glycoforms were down-selected prior to analysis of glycan-specific IgE responses, resulting in evaluation of 8, 5, and 3 glycoforms at Weeks 0, 8, and 10, respectively, in HVTN 302. Most participants at each time point had glycan-specific IgE values below 100 (**Table S4**). Similarly, anti-PEG IgE responses were rarely detected; only one response was detected at week 8 (titer = 7).

In IAVI G002, overall vaccine-matched IgE responses remained very low (**Figure S3C-E**). However, cases exhibited lower lumazine synthase-specific IgE compared with non-cases at week 10 (median 5.0 vs. 15.3; *p* = 0.04; **Figure S3E; Table S5**). The IgE detection antibody binds to other isotypes (IgG, IgA, IgM) at a range of 20-86 Net MFI. Because the observed signal with the anti-IgE detection antibody was typically below 100 Net MFI (**Table S5**), we cannot rule out the possibility that the measured signal reflects detection of non-IgE isotype antibodies within this overlapping range; however, IgG and IgM measurements are described below. Most participants had glycan-specific IgE values <100, and the down-selected glycan-specific IgE responses (5, 4, and 2 glycoforms at Weeks 0, 8, and 10, respectively) were not significantly different (**Table S6**). Anti-PEG IgE responses were also rare: none were detected among cases, whereas five responses were detected among non-cases across weeks 0, 4, 8, and 10 (titers <50).

### Vaccine Antigen-Specific IgG and IgM Antibody Responses

Cases and non-cases in both trials had significant induction of post-vaccination IgG responses against the vaccine-matched HIV Env antigens. HVTN 302 cases and non-cases had high vaccine-matched IgG response rates from week 10 onward (**Figure S4A and B**) with no significant differences between cases and non-cases at any timepoint.

In IAVI G002, IgG responses across the vaccine-matched antigens were similar among both cases and non-cases (**Figure S4C-E**). Significantly lower lumazine synthase-specific IgG was seen among cases vs. non-cases at week 10 (median 45,226 vs. 57,254; *p* < 0.001; **Figure S4E**). Similarly, significantly lower lumazine synthase-specific IgM was observed among cases versus non-cases (median 116.0 vs. 415.0; p = 0.03) at the first visit post-urticaria (**Figure S4F**). No other significant differences were observed.

For glycan-specific IgG in HVTN 302, responses were analyzed for 26, 14, and 6 glycoforms at weeks 0, 8, and 10, respectively (**Tables S7**). In IAVI G002, IgG responses were analyzed for 14, 10, and 4 glycoforms at weeks 0, 8, 10, respectively (**Tables S8**). IgM responses were analyzed for all 95 glycoforms at each time point for both trials. Glycan-specific IgG and IgM responses varied by glycoform, with IgM responses generally higher than IgG (**Tables S7 and S8**). After adjustment for multiplicity, no significant differences were observed between cases and non-cases at any time point in either trial. At the first visit post-urticaria, after adjustment for multiplicity, no significant differences in glycan reactivity were observed in HVTN 302, whereas in IAVI G002, IgM responses to glycoform 421Sp12 was significantly higher in cases than non-cases (median 2400 vs. 274; *p* = 0.001; q = 0.137).

### PEG-Specific Responses: Pan-Ig, IgG1, IgG3, IgM

In HVTN 302, PEG-specific pan-Ig antibody titers were significantly higher in cases compared with non-cases at baseline (median 559.0 vs. 151.0, p=0.02) and 2 weeks post-dose 1 (4720.0 vs. 788.5, p=0.003; **Figure 3A**). At dose 2 and 2 weeks post-2^nd^ vaccination, the median of PEG antibody titers was higher among cases compared to non-cases (dose 2 median 1800.0 vs. 671.0, p=0.122; 2 weeks post-2^nd^ vaccination median 4255.0 vs. 1475.0, p=0.122), but not significant. There was a trend to higher PEG antibody titers in cases at the first post-urticaria visit compared with the matched timepoint in non-cases (median 3840.0 vs. 1140.0, p=0.058; **Figure 3B**).

**Figure 3.**
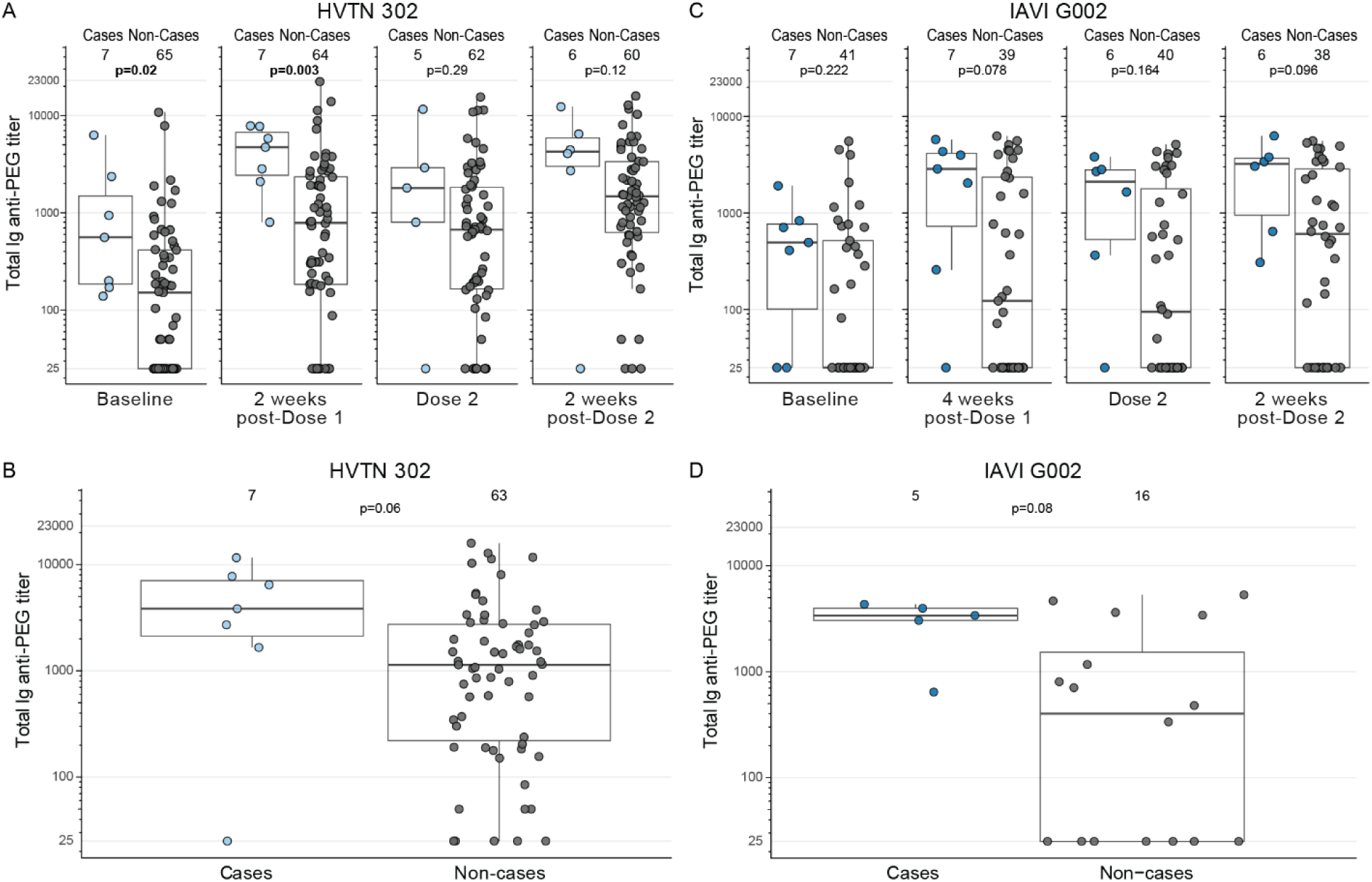
Longitudinal and post-AE total Ig anti-PEG binding antibodies. ID50 titers for total anti-PEG Ig at all time points for cases vs. non-cases in A) HVTN 302 and B) IAVI G002. Post-AE matched time point in C) HVTN 302 and D) IAVI G002.

In IAVI G002, PEG-specific pan-Ig antibody titers were not significantly different at baseline between cases and non-cases (**Figure 3C**). At 4 weeks post-1^st^ vaccination, there was a trend towards higher PEG antibody titers in cases compared with non-cases (median 2860.0 vs. 123.0, *p* = 0.078; **Figure 3C**). PEG antibody titers were not significantly higher in cases vs non-cases at dose 2 and 2 weeks post-2^nd^ vaccination. There was a trend to higher PEG antibody titers in cases at the first post-urticaria visit compared with matched timepoint in non-cases (median 3400.0 vs. 408.0, *p* = 0.084; **Figure 3D**).

Isotype-specific anti-PEG titers were determined in samples with confirmed positive pan-Ig PEG antibody responses. In HVTN 302, cases had significantly higher PEG-specific IgG1, IgG3, IgG4, and IgM titers compared to non-cases at 2 weeks post-dose 1 (IgG1 median 322.8 vs. 16.1, *p* = 0.01, q = 0.02, **Figure 4A**; IgG3 median 528.4 vs. 2.0, *p* = 0.01, q = 0.01, **Figure 4B**; IgG4 median 16.0 vs. 16.0, *p* = 0.04, q = 0.05, **Figure 4C**; IgM median 385.5 vs. 40.2, *p* < 0.001, q = 0.001, **Figure 4D**). IgM titers were also significantly higher among cases than non-cases at baseline (median 37.1 vs. 2.5, *p* = 0.002, q = 0.008). IgG4 titers were significantly higher among cases than non-cases at 2 weeks post-dose 2 (median 58.0 vs. 16.0, *p* = 0.012, q = 0.06, **Figure 4D**). When comparing the first timepoint after urticaria onset for cases vs. matched non-cases, the PEG-specific titers among cases were numerically but not significantly higher than the non-cases for IgG1 (median 203.2 vs. 39.8, *p* = 0.10, q = 0.17) and IgM (median 511.7 vs. 115.6, *p* = 0.06, q = 0.15) and were significantly higher for IgG4 (median 49.1 vs. 16.0, *p* = 0.02, q = 0.08, **Figure S5**).

**Figure 4.**
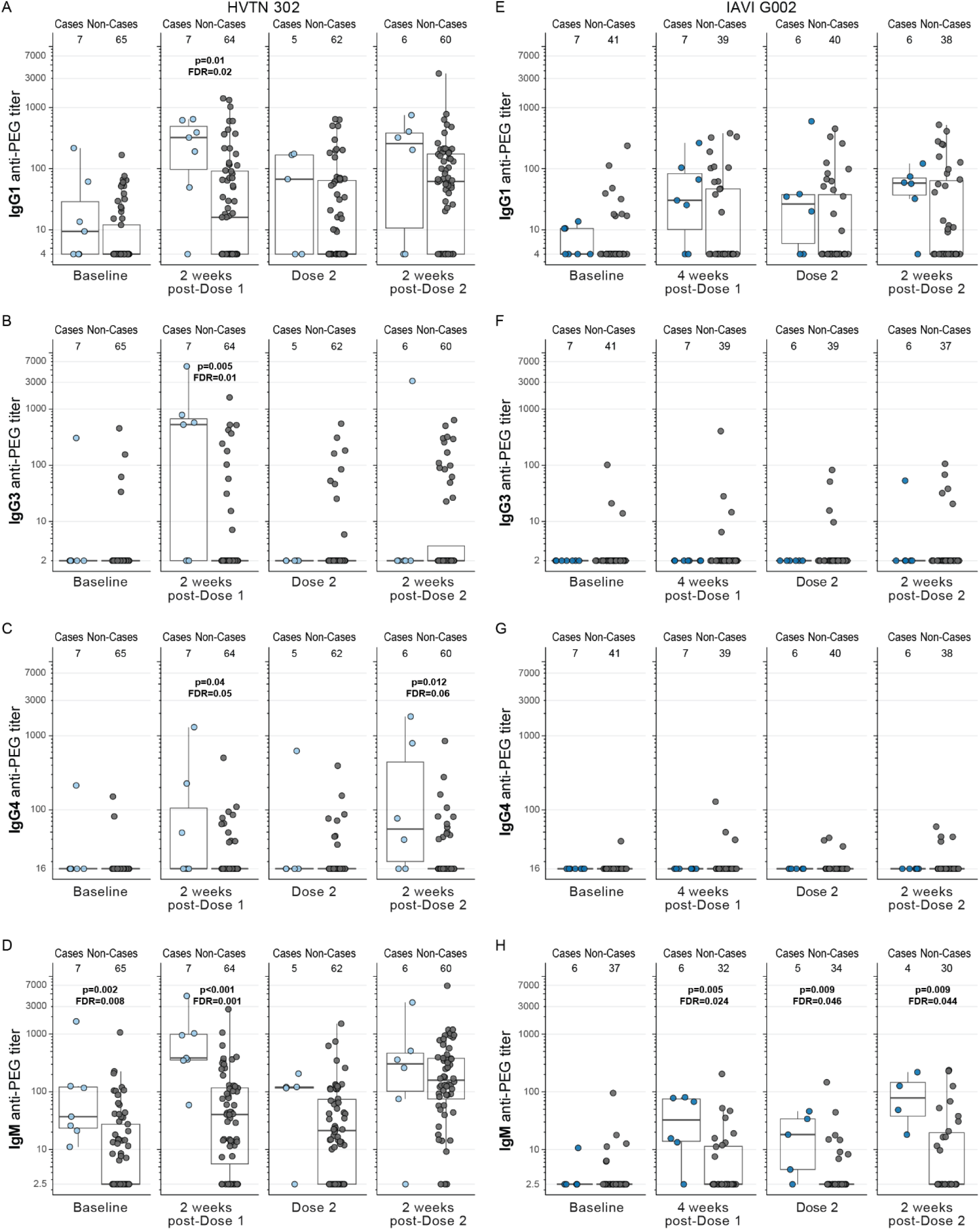
Longitudinal isotype- and/or subclass-specific PEG antibody titers in cases and non-cases. Samples with positive total Ig anti-PEG responses were tested for isotype-specific anti-PEG responses. Samples with negative total Ig anti-PEG responses were imputed as ½ LOD for analyses. HVTN 302 A) IgG1, B) IgG3, C) IgG4, D) IgM and IAVI G002 E) IgG1, F) IgG3, G) IgG4, H) IgM anti-PEG ID50 titers or imputed negative titer are plotted in boxplots (left: cases, right: non-cases) by study and timepoint.

In IAVI G002, PEG-specific IgG antibodies were primarily of the IgG1 subclass with little to no PEG-specific IgG3 or IgG4 detected at any timepoints and no significant differences were observed between cases and non-cases (**Figure 4E-G**). PEG-specific IgM titers were generally very low but significantly higher in cases compared to non-cases at 4 weeks post-dose 1 (41.5 vs. 2.5, *p* = 0.005, q = 0.024), dose 2 (18.1 vs. 2.5, *p* = 0.009, q = 0.046), and 2 weeks post-dose 2 (87.7 vs. 2.5, *p* = 0.009, q = 0.044, Figure 4H).

In both trials, anti-PEG antibodies were detected in many participants at baseline and tended to increase after vaccination and were comprised of IgM and IgG1, and, in HVTN 302, IgG4 (**Figure S5**). PEG-specific IgM antibodies were significantly higher in cases compared to non-cases in both trials at multiple timepoints but were generally lower in IAVI G002.

### Th1 and Th2 Responses

In HVTN 302, fewer cases received all 3 study vaccinations (29%; 2/7) compared to non-cases (95%; 56/59); additionally, 57% and 14% of cases received 2 or 1 vaccination, respectively. Both CD4+ and CD8+ T cell responses were lower after the “third vaccination” among cases compared to non-cases (**Figure S6 and Figure S7**).

In IAVI G002, 71.4% (5/7) of cases vs. 90.2% (37/41) of non-cases received all scheduled study vaccinations. In IAVI G002, nominal differences in vaccine-specific Th1 responses were observed at weeks 8 and 16, with a tendency to lower CD4⁺ T-cell IFN-γ/IL-2 responses in cases vs non-cases (**Figure S8A; Table S9**). Th2 (IL-4/IL-5/IL-13 with CD154) CD4⁺ T-cell responses were overall very low (median ∼0.0001%) in both cases and non-cases at both timepoints (**Figure S8B**). Vaccine-specific CD8⁺ T-cell responses were low at week 8, however we observed reduced LumSyn-specific CD8⁺ T-cell responses in cases compared with non-cases (median 0.001% vs. 0.0415%, *p* = 0.021, q = 0.433) (**Figure S8C**). By week 16, LumSyn-specific CD8⁺ T-cell responses had increased in magnitude but were no longer different between cases and non-cases. None of these differences met the preset multiplicity-adjusted significance thresholds. Collectively, these findings suggest that there was no association between vaccine-induced Th2 responses and urticaria.

## Discussion

In two open-label phase 1 studies conducted in the USA (HVTN 302 and IAVI G002), urticaria was observed following vaccination with HIV immunogens delivered via an mRNA–LNP platform. These events prompted a post hoc exploratory investigation focused on participants who developed urticaria-related adverse events. Because CSU represents a clinically heterogenous syndrome defined by shared effector pathways rather than a single mechanism, we adopted a broad case definition to capture the spectrum of presentations observed(2,3). The laboratory analyses were designed to evaluate immunologic pathways plausibly linked to mast cell and basophil activation, which underlie the clinical spectrum(5).

The incidence of urticaria among >100,000 participants enrolled in clinical trials of other vaccines utilizing the same mRNA-LNP platform was substantially lower than the incidence observed in the two trials and comparable to the background incidence of CSU(2). Closely related HIV Env immunogens evaluated as recombinant protein vaccines were not associated with urticaria in prior clinical studies(7,8). Together, these observations suggest that neither the mRNA-LNP platform alone nor the HIV immunogen sequence/structure alone is sufficient to explain the higher rate of urticaria observed in these two clinical trials. Notably, in a related African study (IAVI G003) evaluating one of the same mRNA vaccines as in IAVI G002 (eOD-GT8 60mer), post-vaccination pruritus was reported by two participants, but urticaria, including dermatographism and angioedema, were not observed(2).

Among candidate biomarkers evaluated, several tests are used clinically for clinical management of CSU, including the basophil activation tests (BAT) and total serum IgE. In HVTN 302, 5 out of 7 urticaria cases demonstrated transient increased basophil activation, whereas only 1 of 7 cases in IAVI G002 showed elevated activation at any timepoint. Basophil activation responses did not reflect the chronicity or severity of symptoms. Importantly, basophil activation was assessed only in cases; therefore, comparisons with non-cases were not possible. In addition, clinical CD203c-based basophil assays are imperfect, with reported sensitivities for detecting Type IIb autoimmune CSU in the range of approximately 70–80%, depending on comparator and methodology(9,10).

Total IgE has value in CSU endotype stratification rather than diagnosis(11). Type I (autoallergic) CSU is associated with IgE autoantibodies and typically normal or elevated total IgE(12) whereas lower baseline total IgE has been associated with Type IIb autoimmune CSU and with positive basophil activation tests(9,13). In IAVI G002, baseline total IgE levels were significantly lower in cases compared to non-cases, potentially consistent with a Type IIb-like phenotype. However, this association was not observed in HVTN 302. Moreover, alignment between low IgE and basophil reactivity was not consistently observed, arguing against a classical autoimmune CSU mechanism.

Across multiple assays, there was no evidence of induction of vaccine-specific IgE (against HIV-1 immunogens, glycans, or PEG) nor evidence of Th2-skewed responses among cases. These findings do not support an IgE-mediated Type I hypersensitivity mechanism. This may be clinically relevant to these participants given that several therapies used in CSU, target IgE or Th2 pathways (e.g. the anti-IgE omalizumab, the anti-IL-4 dupilumab)(5).

Given the approximately 1–3-week delay in onset of the urticaria following vaccination, adaptive immune mechanisms were explored. In HVTN 302, PEG-specific pan-Ig and IgM titers were higher among cases vs. non-cases at baseline and after the first vaccination, along with elevations in anti-PEG IgG (IgG1, IgG3 and IgG4). In IAVI G002, following vaccination, elevated PEG-specific IgM titers were observed among cases, but titers were comparatively very low and there were no significant differences in PEG-specific pan-Ig at any of the time points tested. Most participants in both studies had previously received one or more vaccinations with COVID-19 mRNA vaccines containing the same or similar PEG as in the HIV study vaccines (1,2). Elevated IgG antibodies to PEG in these participants could have been due to prior exposure to PEG in the vaccines or from other non-vaccine sources. Baseline anti-PEG IgM levels were elevated mainly in HVTN 302 participants, suggesting a more recent exposure to PEG.

Anti-PEG antibodies have been implicated in immediate hypersensitivity reactions to PEGylated therapeutics and mRNA COVID-19 vaccines (14,15). However, the phenotype described in those settings is typically acute rather than delayed chronic or recurrent urticaria. Furthermore, anti-PEG antibodies are detectable in a substantial fraction of the general population, including ∼72% in one study, without clinical disease(16,17). Boosting or induction of anti-PEG antibodies after mRNA COVID vaccination has been documented, but available studies have not shown consistent associations with clinical outcomes(18,19). In our data, no clear PEG titer threshold distinguished cases from non-cases, arguing against a simple mechanism.

The observed events were mild to moderate in severity, responsive to antihistamines, and improved over time. These findings help inform the continued clinical evaluation of HIV immunogens via mRNA platforms. Careful monitoring for urticaria with standardized case definitions, inclusion of placebo controls (https://clinicaltrials.gov/study/NCT06694753), and dermatologic and allergy consultation, will be critical in future trials. Dose reduction may represent a potential mitigation strategy, as dose-dependent reactogenicity and immunogenicity has been described for mRNA vaccines^33^.

This investigation has several limitations. The trials differed by investigational products, dosing regimens and sampling schedules. This retrospective analysis was conducted post hoc following completion of two open label studies without placebo controls. Observed differences in biomarker assay results may at least in part reflect underlying host characteristics associated with susceptibility to urticaria. In addition, although multiplicity adjustments were applied within selected assay-objective families, type I error was not controlled across the full set of analyses; therefore, statistically significant findings should be considered nominal and hypothesis-generating. Other limitations were that some assays of pathways implicated in CSU (e.g. complement activation, IgG2 subclass analysis) were not done and some assays were tested using samples only from cases (e.g. basophil activation test). PBMC sampling was limited and timing differed between the trials. Skin biopsies were not available for most cases. Lastly, discontinuation of vaccination among cases resulted in differential antigen exposure, potentially confounding later immunogenicity comparisons.

The mRNA platform remains central to advance HIV vaccine discovery and development. The urticaria and dermatographism observed in these studies were not associated with evidence supporting the most well-described mechanisms mediated by IgE and involving mast cells and basophils. The unexpected clinical findings therefore remain unexplained and may have a multifactorial and/or multi-hit etiology, resulting from an interaction between the host immune system and combinations of particular immunogens and the LNP platform. Carefully designed, controlled studies with mechanistic sampling will be required to define risk factors and biological pathways underlying these events while enabling continued advancement of mRNA-based HIV immunogens.

## Data Availability

All data produced in the present study are available upon reasonable request to the authors

## Acknowledgements

The authors gratefully acknowledge the study participants whose commitment made this research possible. We thank the clinical site investigators, study coordinators, nurses, and support staff for their dedication to participant care and the conduct of the study. We also recognize the contributions of the laboratory scientists, research staff, HVTN and IAVI core staff, Statistical Center for HIV/AIDS Research and Prevention, and technical personnel whose efforts were essential to the generation, processing, and analysis of the data presented in this work. Jason DelCarpini, Laura Brunner, Douglas Donaldson and Javier Aguilera for their contributions to anti-PEG analyses. Lisa Donohue for figure artwork. We also acknowledge the members of the AE Working Group including former and current colleagues from the National Institutes of Health (NIH), Gates Foundation, the HIV Vaccine Trials Network (HVTN), Fred Hutchinson Cancer Center, Duke University, Scripps Research, and Moderna for their scientific guidance and collaborative contributions, including Carlos Diazgranados, Janet McNicholl, Mary Marovich, Pervin Anklesaria, Susan Barnett, and Sunny Himansu. Their input helped inform study design and analytical strategies.

