## Supplemental Materials for "Analysis of Immunologic Biomarkers of Urticaria in Two HIV mRNA Vaccine Trials"

**Figure S1.** MRGPRX2 mast cell activation (all time points)

**Figure S2.** Total IgE at first visit post AE and total IgE fold-change.

**Figure S3.** Vaccine insert-specific IgE responses

**Figure S4.** Vaccine insert-specific IgG responses

**Figure S5.** Isotype-specific anti-Peg post AE

**Figure S6.** CD4 Th1 responses in HVTN 302.

**Figure S7.** CD4 Th2 responses in HVTN 302.

**Figure S8.** CD4 and CD8 T cell responses in G002

*See Supplemental Excel Workbook*

**Table S1.** Number of subjects per assay, antigen, visit, study and case status in HVTN 302.

**Table S2.** Number of subjects per assay, antigen, visit, study and case status in IAVI G002.

**Table S3.** Median BAMA IgE responses (MFI) per antigen, case status and timepoint in HVTN 302.

**Table S4.** HVTN 302 glycan array IgE responses

**Table S5.** Median BAMA IgE responses per antigen, case status and timepoint in IAVI G002.

**Table S6.** IAVI G002 glycan array IgE responses.

**Table S7.** Median glycan IgG and IgM responses per antigen, case status and timepoint in HVTN 302.

**Table S8.** Median glycan IgG and IgM responses per antigen, case status and timepoint in IAVI G002.

**Table S9.** IAVI G002 antigens tested in ICS assay data.

**Supplemental Methods**

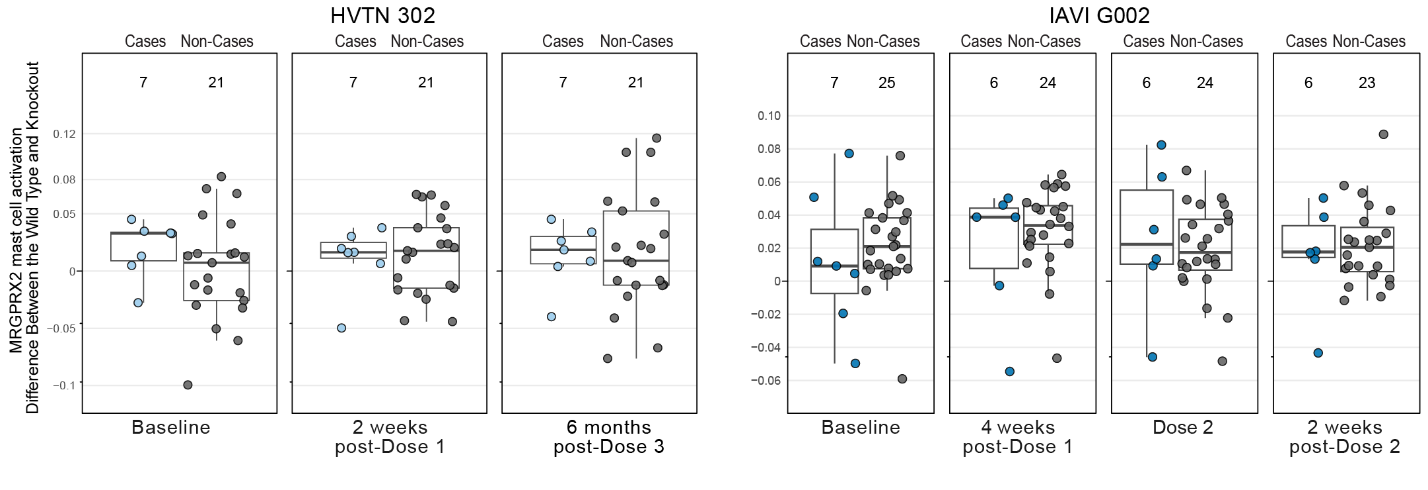

**Figure S1. MRGPRX2 mast cell activation.** Responses for cases and non-cases in HVTN 302 (left) and IAVI G002 (right) at all timepoints.

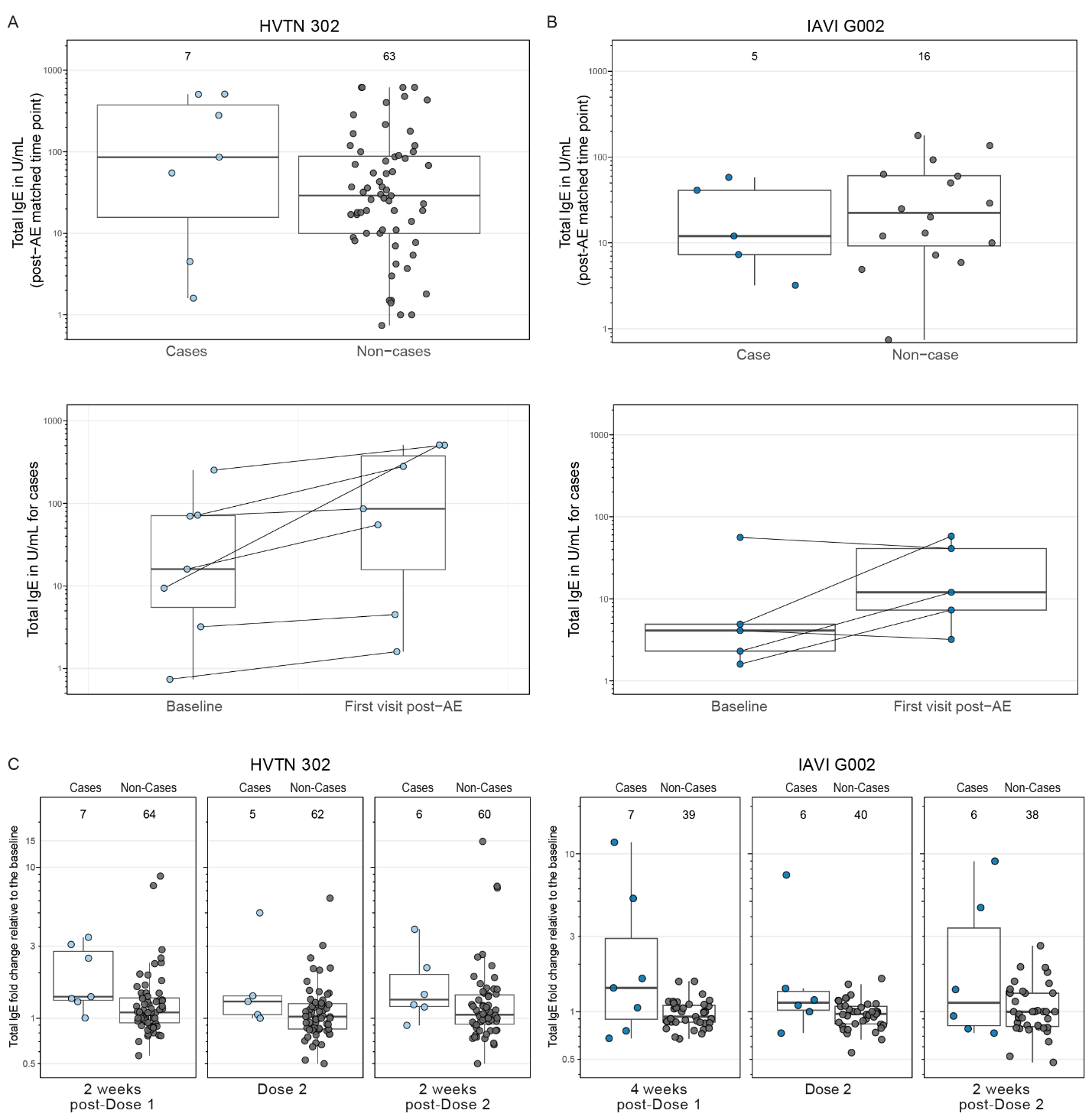

**Figure S2. Total IgE at first visit post AE and total IgE fold-change.** Total IgE at first visit post-AE (or matched timepoint) for cases vs. non-cases (upper) and at baseline and at the first visit post-AE (lower) in A) HVTN 302 and B) IAVI G002. C) Total IgE fold-change in cases vs. non-cases in HVTN 302 and IAVI G002.

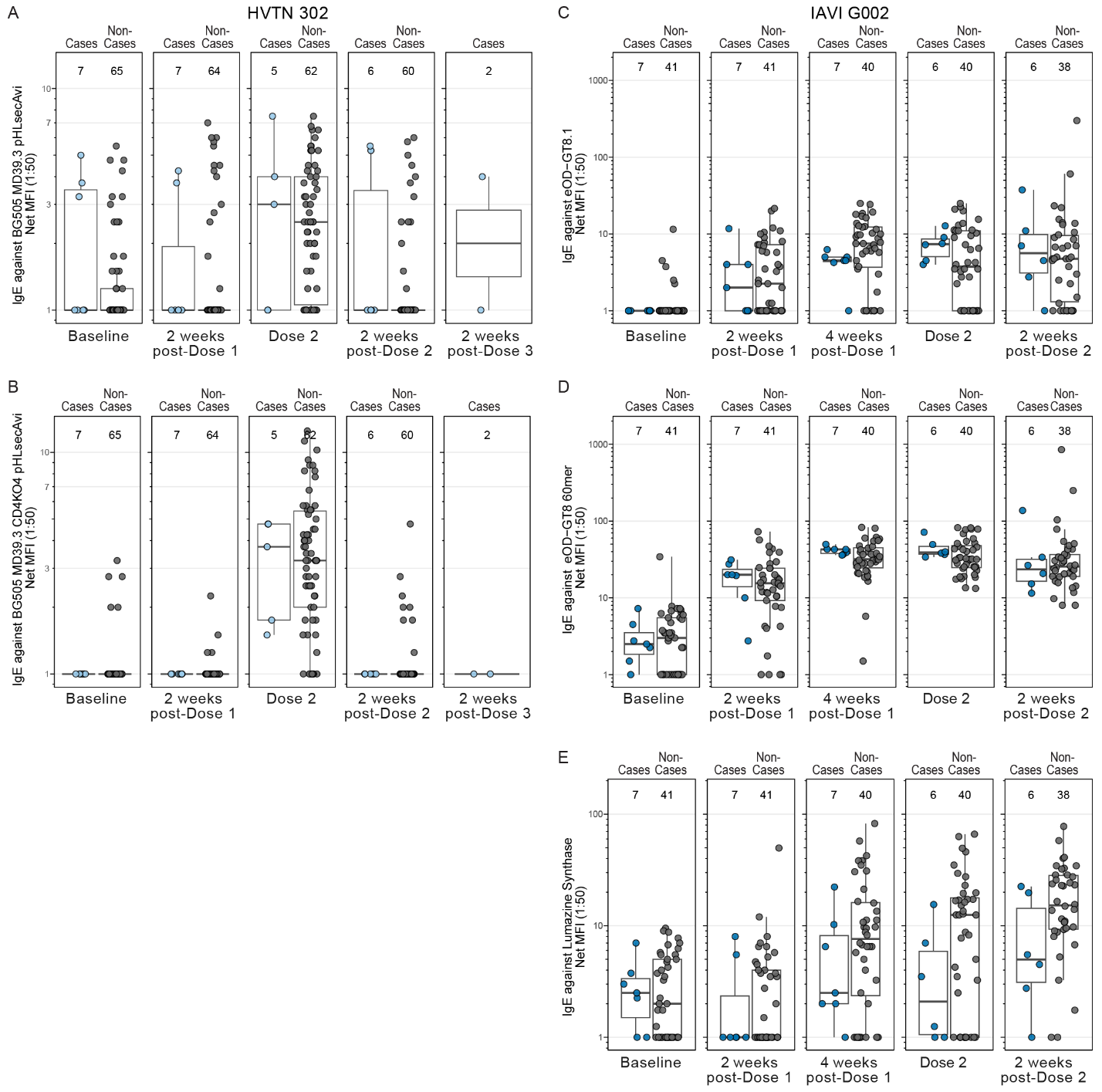

**Figure S3. Vaccine insert-specific IgE binding antibody responses.** Responses in HVTN 302 to A) BG505 MD39.3 and B) BG505 MD39.3 KO. Responses in IAVI G002 to C) eOD-GT8 monomer, D) eOD-GT8 60mer, and E) lumazine synthase. MFI values less than 100 are not likely to be biologically significant.

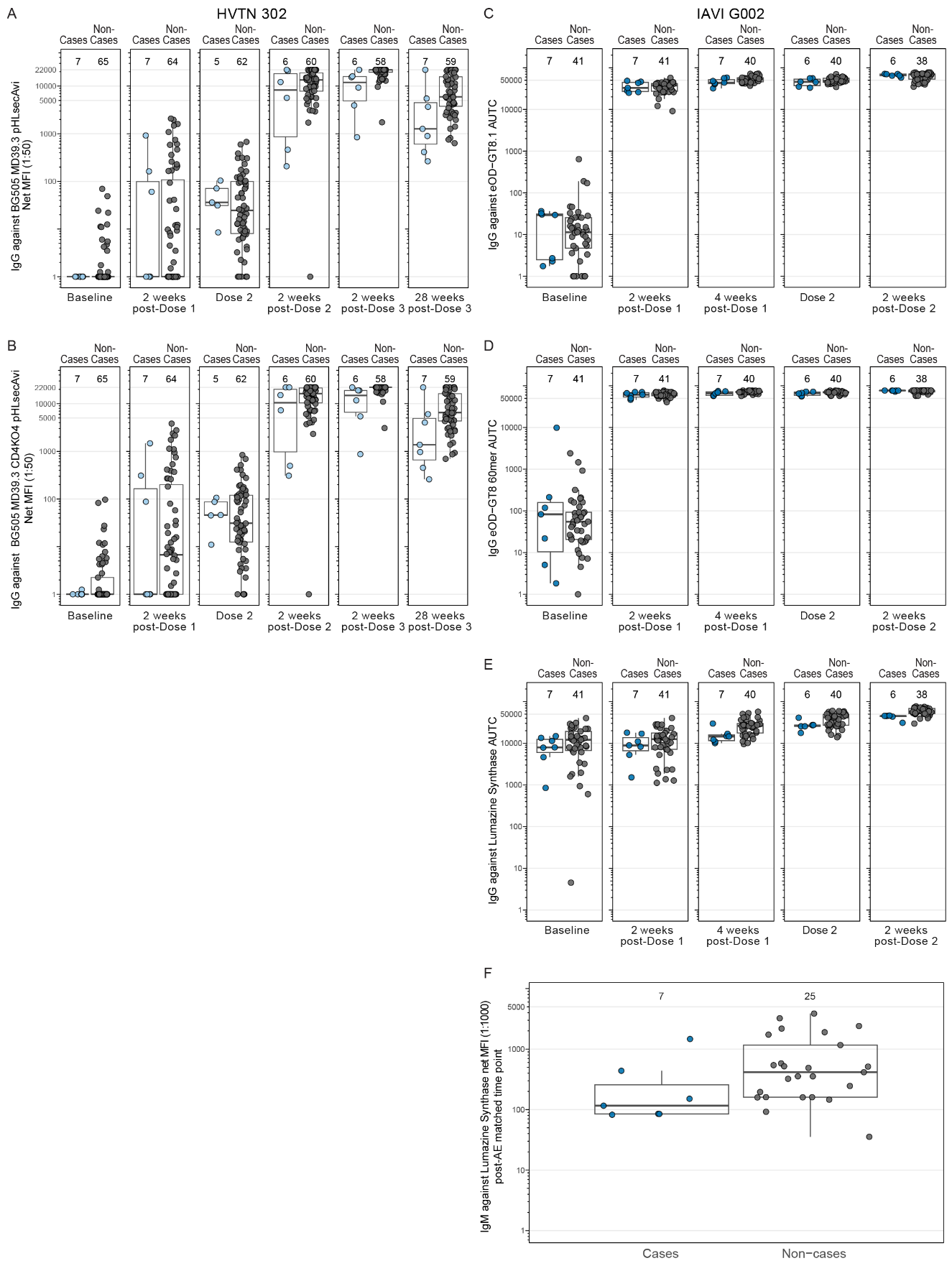

**Figure S4.** Vaccine antigen-specific IgG binding antibody responses in HVTN 302 to BG505 MD39.3 (A) and BG505 MD39.3 KO (B) and in IAVI G002 to eOD-GT8 monomer (C), eOD-GT8 60mer (D), and lumazine synthase (E). (F) Vaccine antigen-specific IgM binding antibody responses in IAVI G002 to lumazine synthase at the first at first visit post-AE (or matched timepoint) (not evaluated in HVTN 302).

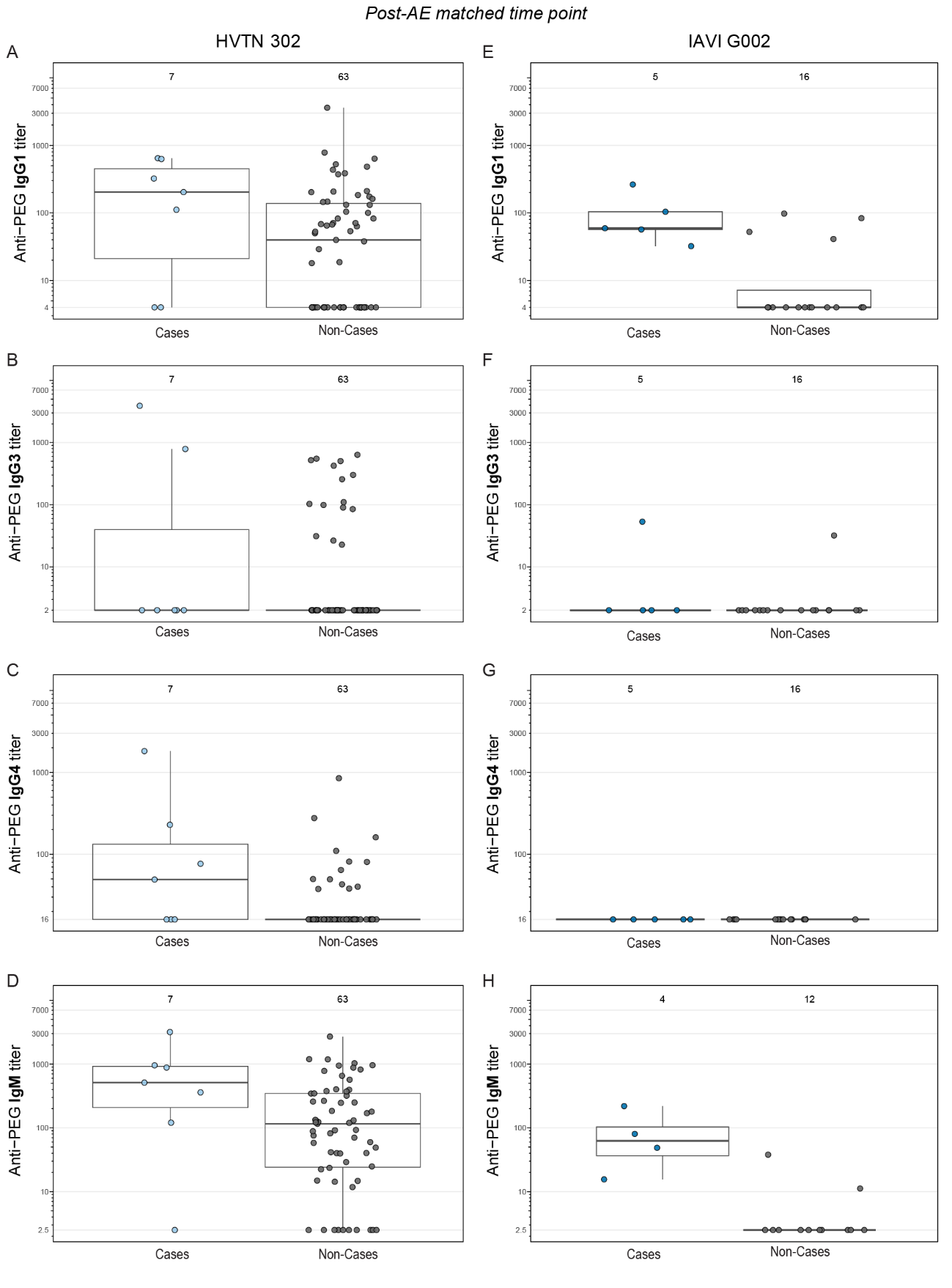

**Figure S5.** Isotype-specific anti-Peg post AE in A) HVTN 302 and B) IAVI G002.

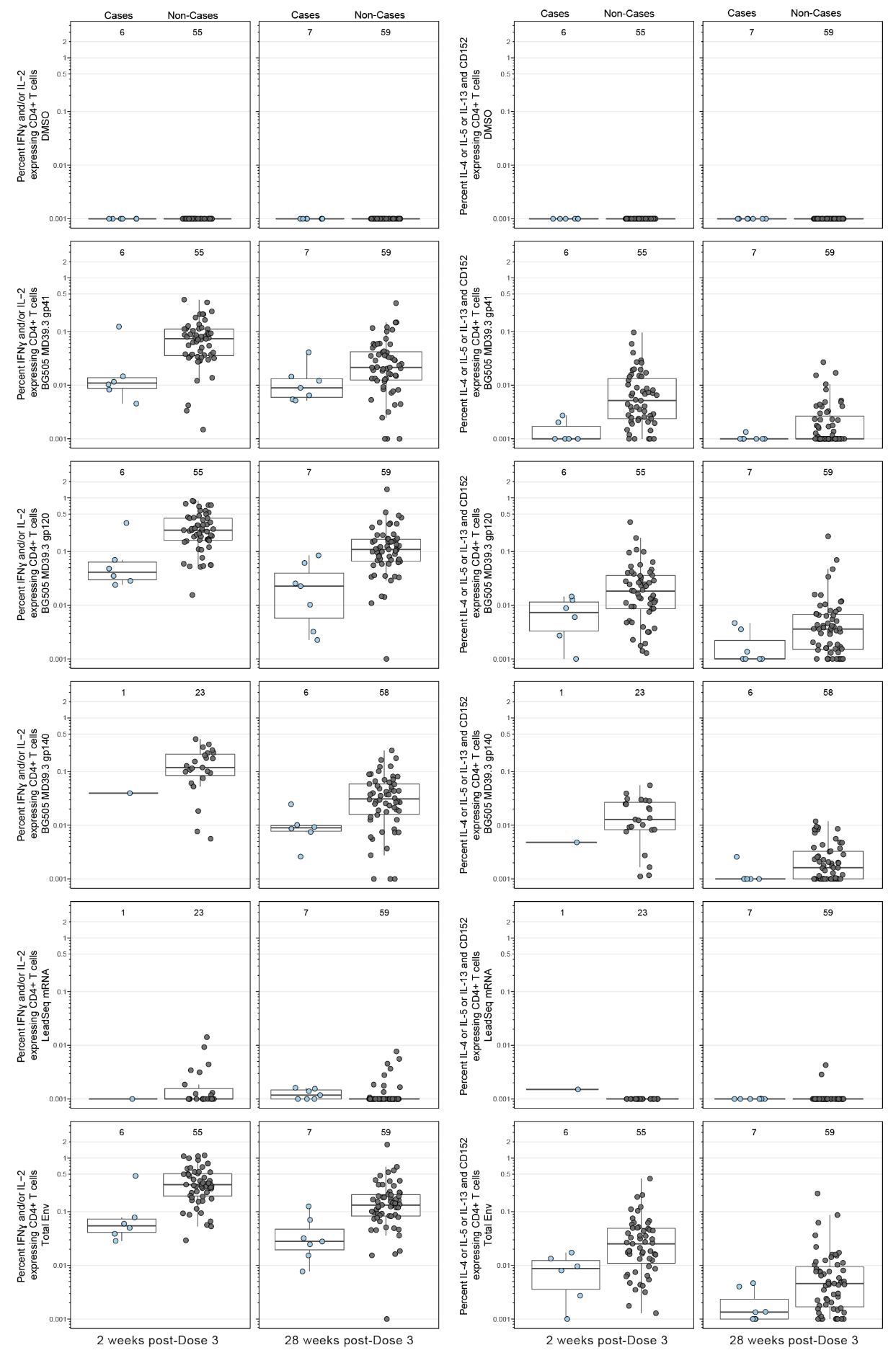

**Figure S6.** CD4 T cell Th1 and Th2 responses in HVTN 302

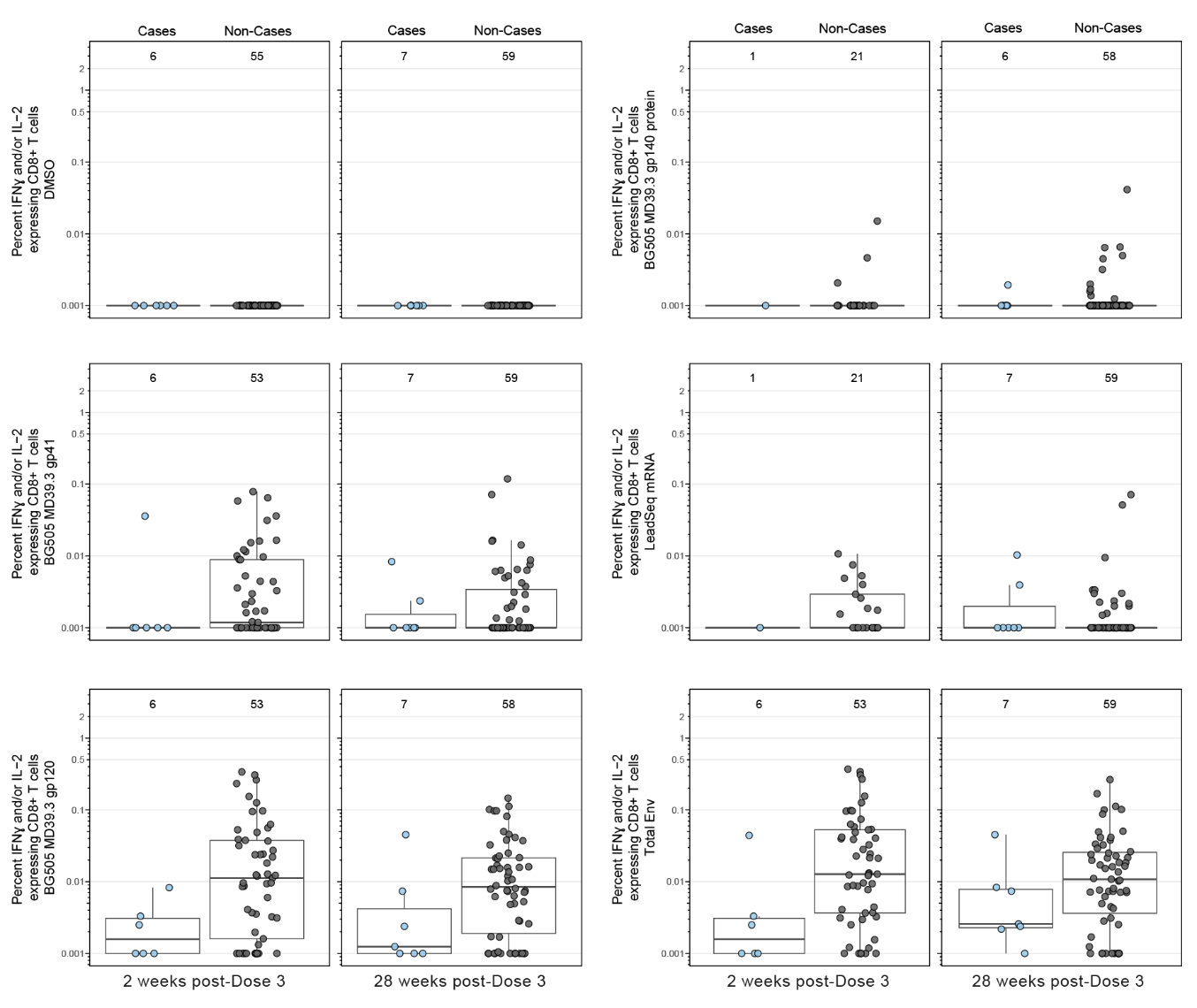

**Figure S7.** CD8 T cell responses in HVTN 302.

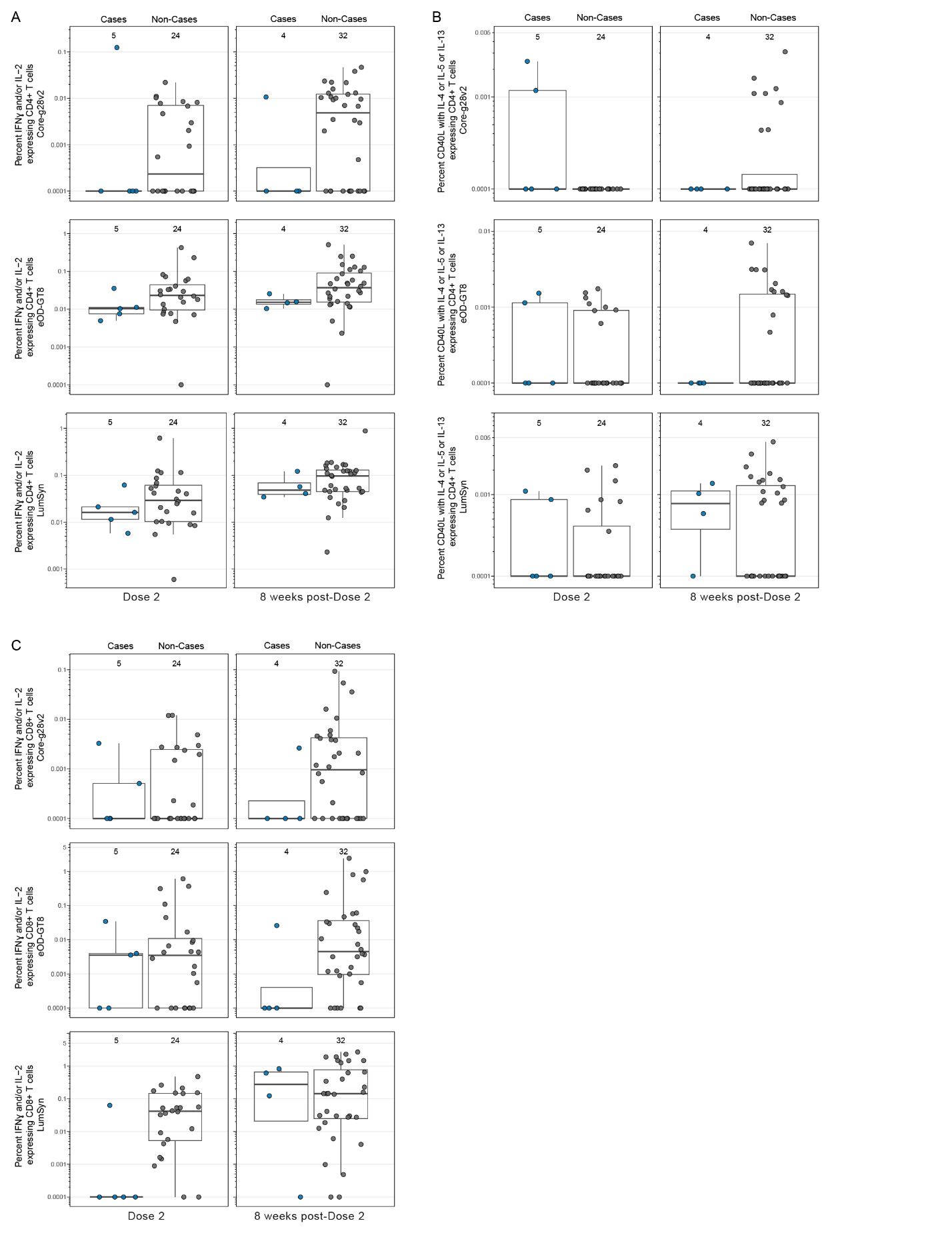

**Figure S8. T cell responses in IAVI G002.** A) CD4 Th1, B) CD4 Th2 and C) CD8 T cell responses

**Supplemental Methods**

**Basophil activation assay**

Serum-mediated basophil activation was measured at National Jewish Health using a clinically validated CD203c basophil activation test^15^. Donor-derived basophils were incubated with participant serum, stained with fluorochrome-conjugated antibodies, and analyzed by flow cytometry (BD FACSCanto). Surface CD203c expression was quantified as the percentage of CD203c⁺ basophils within the IgE⁺ parent gate, with thresholds for positivity defined by established healthy control ranges, 0-12%, as previously reported^15^. Since it is a clinically validated assay with established reference ranges in a healthy population, only cases were tested in this assay.

**MRGPRX2 reactivity**

The MRGPRX2 (Mas-related G protein–coupled receptor X2) research assay designed to evaluate whether mast cells are activated through the MRGPRX2 receptor, an alternative pathway distinct from IgE/FcεRI-mediated activation. A reporter mast cell line expressing MRGPRX2 is stimulated with participant serum and responses are compared with a matched MRGPRX2 knockout (KO) control cell line. The readout is the differential activation between wildtype MRGPRX2-positive and MRGPRX2-KO cells, allowing investigators to determine whether observed mast cell activation is dependent on MRGPRX2. Participant sera were evaluated for reactivity to the mast cell receptor MRGPRX2 in a human LAD2 mast cell line and its MRGPRX2 knockout derivative (Johns Hopkins University, Baltimore, MD)^16^. After incubation with serum, beta-hexosaminidase release was quantified as a measure of degranulation using colorimetric substrate conversion. Results were expressed as the percentage of total cell-associated enzyme released. Each sample was tested in triplicate with appropriate positive and negative controls, following protocols previously described^16^. MRGPRX2 responses were assessed in cases and a subset of non-cases matched to cases at a 3:1 ratio based on vaccine group and number of vaccinations received.

**Total IgE quantification**

Total IgE concentrations were determined using a validated magnetic bead-based multi-analyte profiling platform (IQVIA, Austin, Texas)^17^. Serum samples were incubated with microsphere multiplexes, followed by biotinylated reporter antibodies and streptavidin–phycoerythrin labeling. Fluorescence intensity was quantified on a Luminex instrument, and concentrations were interpolated from an 8-point standard curve. Each plate included calibrators and three-level controls; only assays meeting predefined acceptance criteria were reported, as previously described for multiplexed bead-based assays^17^. Values were reported if they were at or above the least detectable dose (0.35 U/mL), which represents the lowest amount of analyte that can be reliably differentiated from a blank sample.

**Binding antibody multiplex assay (BAMA)**

Serum HIV-1 IgG, IgG1, IgG4, IgE, and IgM responses against vaccine matched antigens were measured on a Bio-Plex instrument (Bio-Rad) using a custom HIV-1 Luminex research assay^18^. The readout is background subtracted median fluorescent intensity (MFI), where background refers to the antigen-specific plate level control (i.e., a blank well containing antigen-conjugated beads run on each plate). The positive controls were GL-VRC01 (germline VRC01 mAb), VRC01 IgG, IgE, and IgM monoclonal antibodies, anti-6X HIS epitope tag (for His-tagged proteins), CH31 mAb, KG064-nonVRC01c_099 (eOD-GT8-specific mAb), Ng-IGL (eOD-GT8/CD4bsspecific mAb), S2102-m11 nonVRC01c (core-g28v2-specific mAb), 2G12 mAb, and purified IgG1 or IgG4. Blank beads and blank wells (antigen-coupled beads + detection antibody) served as negative controls for non-specific binding. Results with group median MFI <10 were excluded from statistical comparisons.

**Glycan microarray**

Serum IgG, IgE, and IgM antibody responses to glycans were assessed at Scripps Research using a custom research glycan microarrays containing 95 glycans that included glycans that match the typical glycosylation patterns present on HIV Env. Serum samples were applied to printed microarray slides, followed by fluorescently labeled secondary antibodies specific for IgG, IgM, or IgE. Slides were scanned on an InnoScan 1100AL scanner, and fluorescence intensity was extracted with Mapix software. Six replicate spots per glycan were analyzed, and mean fluorescence intensity was reported for each isotype, as described previously^19^. For statistical comparisons, glycoform results were down-selected for a given isotype and time point using the following criteria: at least 10% of the case-control cohort per trial had a response magnitude ≥ 100 (i.e., ≥7 samples in HVTN 302, n ≥ 5 samples in IAVI G002). For display and analysis, all magnitudes are truncated at 100. Glycoforms with responses that did not meet these criteria were considered too low to yield meaningful differences between cases and non-cases.

**Anti-PEG antibody assessments**

Pre-existing and vaccine-induced antibodies to the vaccine excipient 1,2-Dimyristoyl-sn-glycerol polyethylene glycol-2000 (DMG-PEG 2000), were assessed using a validated three-tiered ELISA approach (Charles River Laboratories, Mattawan, MI). In the first stage, serum samples were screened for anti-PEG antibodies using a validated pan-Ig ELISA. Streptavidin-coated plates were incubated with biotinylated methyl-PEG (mPEG) washed and then incubated with the serum samples at a 1:50 dilution. After washing, the bound antibodies were detected with a horseradish peroxidase–conjugated anti-Ig detection antibody and developed with TMB substrate. Serum samples with optical density (OD) values above the established cut-point threshold advanced to confirmatory testing. In the confirmatory ELISA, samples were retested at a 1:50 dilution in the presence and absence of free PEG competitor to determine the specificity of the antibody response. PEG specificity was confirmed by competitive inhibition of signal, with samples demonstrating ≥63.8% inhibition considered positive based on the validated confirmatory assay cut point. Samples confirmed positive for anti-PEG antibodies were further evaluated in a titer assay using serial dilultions. Antibody titers were determined by interpolation from the dilution series.

Samples positive in the total anti-PEG assay were further characterized using electrochemiluminescence (ECL)–based isotyping (Moderna, Norwood, MA). Streptavidin-coated MSD plates were coated with biotinylated PEG and bound anti-PEG antibodies were detected with Sulfo-Tag–labeled, isotype-specific secondary antibodies (IgM, IgG1, IgG3, IgG4, IgE). Luminescent signals were measured on the MSD SQ120 instrument, and log titers were interpolated by regression modeling. Assays were optimized for each isotype, and quality control included positive and negative controls for every run^20^.

**T Cell Intracellular Cytokine Staining (ICS)**

Flow cytometry was used to examine HIV-1-specific CD4+ and CD8+T-cell responses using a validated 27-color staining panel (ExperimentAssayID123, AnalysisPlan059). For HVTN 302, the peptide pools evaluated were: 1.) BG505MD39.3 gp120, and 2.) BG505MD39.3 gp41. For G002, the peptide pools evaluated were: 1.) eODGT8, and 2.) Core-g28v2, and 3.) lumazine synthase (LumSyn). Previously cryopreserved PBMCs were stimulated with the synthetic peptide pools or proteins. As a negative control, cells were incubated with DMSO, the diluent for the peptide pools. As a positive control, cells were stimulated with the polyclonal stimulant staphylococcal enterotoxin B (SEB). There were no replicates except for the negative control, which had two replicates. Several criteria were used to determine if data from an assay were acceptable and could be statistically analyzed. After sample thawing and overnight incubation, the viability of the PBMC must have been 66% or greater for testing to have proceeded. If it was not, a new specimen for that participant at that timepoint was thawed for testing. If the PBMC viability of the second thawed aliquot was below this threshold, the ICS assay was not performed and no data were reported to the statistical center for the participant and timepoint. For the negative control acceptance criteria, if the average cytokine response for the negative control wells was above 0.1% for either the CD4+ or CD8+ T cells, the sample was retested. If the retested results were above 0.1%, the data were excluded from analysis; otherwise, the retest data were used. The total numbers of CD4+ and CD8+ T cells must also have exceeded certain thresholds. If the number of CD4+ was less than 10,000 or CD8+ T cells was less than 5,000 for any of the HIV-1 peptide pools or for one of the negative control replicates for a particular sample, data for that stimulation were filtered. If both negative control replicates failed for number of T cells, the sample was retested. If one negative control replicate failed for number of T cells, the negative control replicate with sufficient cells was used.

**Statistical Analysis**

A harmonized case-control, complete case analysis was applied across both trials. Statistical analyses were pre-specified in the statistical analysis plan, including comparisons of biomarkers between cases and controls at each timepoint. To compare cases at the first post-urticaria visit with non-cases, non-case timepoints were selected by matching on visit number and treatment group. Within-case comparisons of biomarkers at baseline versus the first timepoint after urticaria onset were also pre-specified but are not reported for biomarkers measuring vaccine-induced responses, as these are not the focus of this manuscript.

The Wilcoxon rank-sum test was used to compare the biomarker distributions of cases vs. non-cases. The Wilcoxon signed rank test was used to compare biomarker distributions among cases at the post-urticaria onset time point vs. baseline. A Benjamini-Hochberg multiplicity adjustment was applied to control the false discovery rate (FDR) at 0.20 across readouts within each assay and objective^21^. All p-values are two-sided, with p-values less than 0.05 (and FDR q-values less than 0.20 where calculated) deemed statistically significant; FDR was applied only to multiple-outcome assays. R statistical software (version 4.4.0; R Foundation for Statistical Computing) was used for analysis.

Vaccine-specific Th1 (IFN-y and/or IL-2) and Th2 (IL-4, IL-5, and/or IL-13 and CD154) CD4+ and IFN-y and/or IL-2 CD8+ T cell responses were analyzed similarly. However, a more limited number of timepoints were available: at two weeks and at 6 months post-third vaccination (HVTN 302), at dose 2 and at 8 weeks post-second vaccination (IAVI G002).

Spearman rank correlations between antigen-specific IgE and IgG responses were assessed.

**G002 Sensitivity Analysis**

Four additional participants (total n=11) were considered cases by the broader case definition including Pruritis in IAVI G002.

**BAT**

Among the four participants included only in the broader sensitivity-analysis case definition, two showed elevated BAT values. One had a transient spike at week 4 that rose just above the upper limit of the normal reference range (12%), and another was >12% at baseline and showed a steady increase in BAT values through study week 10.

**Total IgE**

While still lower among the sensitivity analysis cases, baseline total IgE levels compared with non-cases where no longer significant (median 16.0 vs. 55.0 U/mL, p = 0.245). As in the primary analysis, no significant differences were observed at subsequent visits (weeks 4, 8, or 10), at the first post-AE timepoint, or among the fold-change analysis.

**Vaccine antigen specific IgE Antibody Responses**

For lumazine synthase-specific IgE, responses among cases compared with non-cases where no longer significantly lower at week 10 (median 10.1 vs. 15.3; p = 0.095).

**Vaccine Antigen-Specific IgG Antibody Responses**

Lower lumazine synthase-specific IgG among cases compared to non-cases at week 10 observed in the primary analysis holds for the broader case definition (median 45,521 vs. 57,254; p = 0.04; FDR = 0.33) however no longer significant after multiplicity adjustment.

**PEG-Specific Responses: Pan-Ig, IgG1, IgG3, IgM**

As in the primary analysis, PEG-specific pan-Ig antibody titers were not significantly different at baseline between cases and non-cases in the sensitivity analysis. At 4 weeks post-1st vaccination, in the sensitivity anlaysis, we observed higher PEG antibody titers in cases compared with non-cases (median 2860 .0 vs. 123.0, p = 0.014). PEG antibody titers were significantly higher in cases vs non-cases at dose 2 (median 2425 vs. 95; p=0.018) and 2 weeks post-2nd vaccination (median 3225 vs. 607.5; p=0.006). In the sensitivity analysis, PEG antibody titers were significantly higher among cases at the first post-urticaria visit compared with matched timepoint in non-cases (median 3970 vs. 109; p=0.002).

In the sensitivity analysis, IgG1 PEG-specific IgG antibodies were significantly higher among cases versus non-cases at 4 weeks post-1st vaccination (median 30.3 vs. 4.0; p=0.014), 8 weeks post-1st vaccination (median 28.6 vs. 4.0; p=0.019), and 2 weeks post-2nd vaccination (median 66.8 vs. 4.0; p=0.017). PEG-specific IgM titers were generally low but, significantly higher among cases compared to non-cases at 4 weeks post-1st vaccination (41.5 vs. 2.5; p=0.004, FDR=0.022), dose 2 (18.1 vs. 2.5, p = 0.009, FDR = 0.046), and 2 weeks post-2nd vaccination (15.3 vs. 2.5; p=0.004, FDR=0.021).

**Th1 and Th2 Responses**

In the sensitivity analysis, looking for differences noted in the primary analysis, nominal differences in vaccine-specific Th1 responses were observed at week 8, including lower CD4⁺ T-cell IFN-γ/IL-2 responses to the lumazine synthase subunit 1 (p = 0.006, q = 0.228) and IL-21 responses to the Core-g28v2.1 protein (p = 0.023, q = 0.488) in cases vs non-cases. At week 16, again looking for differences noted in the primary analysis, differences were less apparent with lower CD4⁺ T-cell IFN-γ/IL-2 responses to the leader sequence (p = 0.085, q = 1) and IL-21 responses to a lumazine synthase subunit 2 (p = 0.307, q = 1) in cases. One difference in the sensitivity analysis met the preset multiplicity-adjusted significance threshold, Th1 responses were significantly lower among cases than non-cases observed at week 8 for CD4⁺ T-cell IFN-γ/IL-2 to the eOD-GT8 subunit 3 (median 0.0001 vs. 0.0072; p=0.002, q=0.141).
